# Genome-wide association study of blood pressure-independent aortic stiffness identifies loci linked with cell-matrix structure

**DOI:** 10.64898/2026.12.18.26370839

**Authors:** Nikhil Paliwal, Albert Henry, Chris Finan, Rhodri H. Davies, Bryan Williams, Anders Malarstig, R. Thomas Lumbers, Alun D. Hughes, Aroon D. Hingorani

## Abstract

Pulse wave velocity (PWV), the standard index of aortic stiffness, is inherently blood-pressure-dependent, confounding genetic discovery of true arterial wall biology. We performed a genome-wide association analysis using a blood pressure-independent aortic stiffness index (β₀) derived from deep learning-based cardiac magnetic resonance (CMR) image segmentation in 45,789 UK Biobank participants. β₀ shared negligible polygenic background with a UK Biobank pulse waveform-derived arterial stiffness index (r_g_ = 0.019, p = 0.85), indicating that it is a complementary vascular phenotype. GWAS identified 17 distinct genetic loci, 14 of which remained genome-wide significant after adjustment for blood pressure and aortic area, with prioritised genes converging on pathways relating to elastin fibre formation (*ELN*, *LTBP4* and *EFEMP1*) and cytoskeletal organisation, together with *HAS2*, which encodes hyaluronan synthase 2. Mendelian randomisation analysis was consistent with a causal effect of blood pressure on β₀, although reverse-direction analyses indicate that bidirectional effects cannot be excluded. These findings provide insights into the genetic basis of aortic wall mechanics and establish a pressure-independent phenotype for vascular genetic discovery.

## INTRODUCTION

Aortic stiffness is a biomarker of vascular ageing with well-established associations with cardiovascular disease (CVD) outcomes. As aortic elasticity declines, the ability to buffer pulsatile flow is diminished, elevating systolic blood pressure (SBP), reducing diastolic blood pressure (DBP), and increasing left ventricular afterload (the pressure against which the left ventricle must eject blood). These haemodynamic changes are thought to accelerate vascular damage and contribute to CVDs like stroke and heart failure.^1–3^

Pulse wave velocity (PWV) is currently the gold standard for measurement of aortic stiffness; it infers stiffness from the speed (distance divided by transit time) at which the pressure wave travels between two arterial sites (typically the carotid and femoral arteries), with faster propagation indicating stiffer arteries. However, PWV is inherently dependent on blood pressure at the time of measurement, therefore a substantial fraction of its variance reflects prevailing pressure load rather than the intrinsic mechanical properties of the aortic wall.^4–6^ This conflation of material properties with haemodynamic state has two important consequences. Clinically, it means PWV cannot distinguish whether arterial stiffness is driven by structural changes in the wall or by elevated pressure. Operationally, it means that a genome-wide association study (GWAS) of PWV will detect genetic variants influencing blood pressure as much as those affecting the vessel wall itself, obscuring the true genetic architecture of aortic mechanics. Consistent with this, a prior GWAS of PWV reported a shared polygenic background with blood pressure and a causal effect of systolic blood pressure on PWV.^7^ Twin and family studies estimate that genetic factors account for moderate variance in aortic stiffness.^8,9^ However, because prior GWAS have relied on BP-confounded measures, and because adjusting for BP also removes the effects of chronic BP-related remodelling of the wall (over-adjustment), particularly as BP and stiffness are probably bidirectionally related, the genetic basis specifically underlying intrinsic aortic wall mechanics has not been characterised. Identifying these determinants is essential to understanding the molecular basis of arterial stiffening and for discovering therapeutic targets that act on the vessel wall rather than on blood pressure.

In this study, we present β₀, a novel imaging-derived vascular trait that overcomes these limitations. β₀ is a pressure-independent aortic stiffness index derived by applying the Hayashi exponential pressure-diameter model to aortic diameters computed using cardiac magnetic resonance (CMR) imaging paired with blood pressure measured at the same visit.^10,11^ By mathematically eliminating blood pressure dependence, β₀ reflects the intrinsic material properties of the aortic wall that PWV cannot cleanly access. Although pressure measurements enter the calculation, they serve to standardise stiffness to a common reference pressure, rather than to describe it at each individual’s prevailing pressure (see Methods).

We performed the first GWAS of β₀ in 45,789 UK Biobank participants of European ancestry, with aortic diameters measured automatically from CMR images using a deep-learning (convolutional neural network) segmentation model. We aimed to identify the loci associated with β₀, to prioritise the genes through which they act, to test whether these loci reflect blood pressure, and to examine the influence of blood pressure and other risk factors on β₀ using Mendelian randomisation. Because β₀ reflects material wall properties standardised for haemodynamic load, this GWAS can uncover biological pathways governing the structural mechanics of the aortic wall that are obscured in conventional arterial stiffness measures.

## RESULTS

### Study population and β₀ phenotype

After quality control and exclusion of participants with prevalent CVDs, our sample comprised 45,789 UK Biobank participants of European ancestry who underwent CMR imaging (21,934 men; 23,855 women). The overall analysis pipeline is summarised in Figure 1. Participant characteristics are summarised in Table 1, stratified by sex. A comparison of the imaging subset with the full UK Biobank cohort is provided in Supplementary Table 1. The men included were slightly older than women (65.6 ± 7.8 vs 64.4 ± 7.6 years) and had higher BMI (26.9 ± 3.9 vs 25.9 ± 4.6 kg/m²), SBP (141.0 ± 14.9 vs 134.5 ± 17.1 mmHg), and DBP (82.5 ± 8.5 vs 78.6 ± 8.9 mmHg; all p < 0.001, Table 1). The mean and SD of β₀ was comparable between men (13.3 ± 6.3) and women (13.3 ± 6.7) (Table 1).

**Figure 1.**
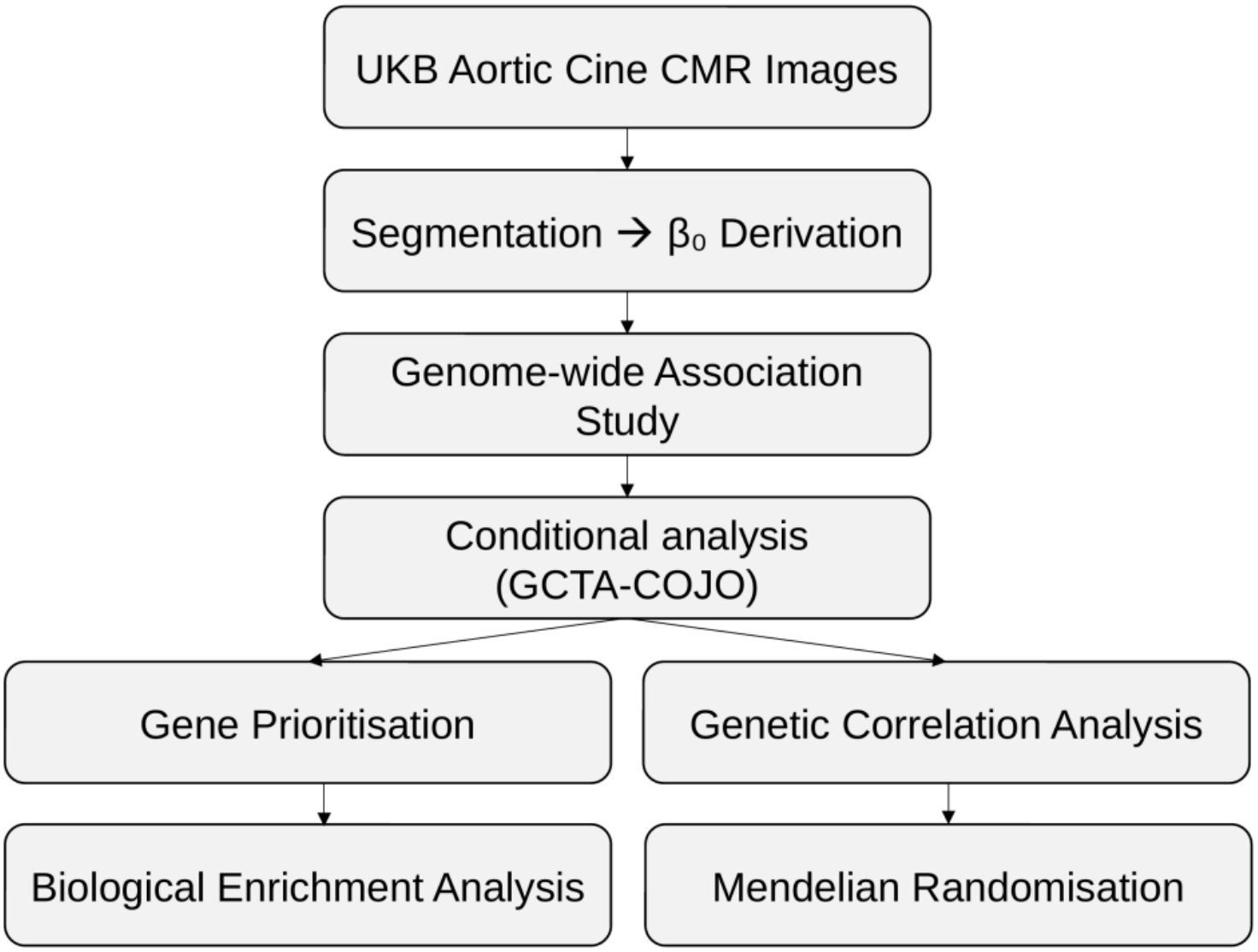
Analytical pipeline for the β₀ GWAS. Flowchart summarising the analytical steps from UK Biobank CMR imaging data to key downstream analyses. UK Biobank aortic cine CMR images (n = 45,789) underwent deep learning-based segmentation to derive β₀. UKB, UK Biobank; CMR, cardiovascular magnetic resonance; GCTA-COJO, conditional and joint analysis implemented in GCTA, used to identify conditionally independent variants at each locus (Supplementary Table 3). Effector genes were prioritised by combining variant-to-gene mapping, the Polygenic Priority Score (PoPS), MAGMA gene-level association and gene-to-variant distance (Supplementary Table 5), and prioritised genes were tested for biological enrichment with g:Profiler (Supplementary Table 6). Genetic correlations were estimated by linkage disequilibrium score (LDSC) regression (Supplementary Table 8), and causal determinants of β₀ were tested by two-sample Mendelian randomisation (MR; Supplementary Tables 9 and 10).

**Table 1.** Baseline characteristics of the participants (n = 45,789), stratified by sex. Values are mean ± SD. BMI, body mass index; SBP, systolic blood pressure; DBP, diastolic blood pressure. P values compare males with females using the two-sided Mann–Whitney U test.

| **Characteristic** | **Male<br>(n=21,934)** | **Female<br>(n=23,855)** | **P value** |
|---|---|---|---|
| Age (years) | 65.6 ± 7.8 | 64.4 ± 7.6 | <0.001 |
| BMI (kg/m<sup>2</sup>) | 26.9 ± 3.9 | 25.9 ± 4.6 | <0.001 |
| SBP (mmHg) | 141.0 ± 14.9 | 134.5 ± 17.1 | <0.001 |
| DBP (mmHg) | 82.5 ± 8.5 | 78.6 ± 8.9 | <0.001 |
| Height (cm) | 176.1 ± 6.5 | 162.8 ± 6.1 | <0.001 |
| Weight (kg) | 83.6 ± 13.2 | 68.7 ± 12.7 | <0.001 |
| β<sub>0</sub> | 13.3 ± 6.3 | 13.3 ± 6.7 | 0.02 |

β₀ was strongly associated with age (standardised β = 0.57 per SD, in a model with sex and BMI; R² = 0.33) and, among blood pressure measures, was correlated with SBP (r = 0.37) and pulse pressure (r = 0.47) but only weakly with DBP (r = 0.04; Supplementary Table 2). Adding SBP and DBP to a model containing age, sex and BMI increased R² from 0.333 to 0.393 (incremental R² = 0.060). Conditional on SBP, DBP was inversely associated with β₀ (standardised β = −0.20), as expected from the dependence of β₀ on ln(SBP/DBP). At the imaging visit, 22.9% of participants were taking blood pressure medication; they were older and had higher blood pressure and β₀ than non-users, but medication use was not associated with β₀ after adjustment for age, sex, BMI, SBP and DBP (standardised β = 0.008, P = 0.39), and the associations with SBP and pulse pressure were unchanged after excluding users (SBP standardised β = 0.374 vs 0.368; incremental R² = 0.056 vs 0.060).

### Genome-wide association study of β_0_

The GWAS of β₀ identified genome-wide significant associations (p < 5×10⁻⁸) at 17 independent genomic loci. The Manhattan plot with annotation of the prioritised genes is presented in Figure 2, and the quantile–quantile plot (Supplementary Figure 1) showed modest genomic inflation (λ_GC_ = 1.07) that was consistent with polygenicity rather than confounding (LDSC intercept = 1.012, SE = 0.008; attenuation ratio = 0.10, SE = 0.06). The SNP-based heritability of β₀ was 0.123 (SE = 0.014). Stepwise analysis identified 20 conditionally independent lead variants at the 17 loci (primary signal per locus shown in Table 2; all 20 conditionally independent variants in Supplementary Table 3). Among all loci, the locus on chromosome 7q11.23 (prioritised gene *ELN*; see Gene prioritisation) showed the strongest association (lead variant 7:73429482 A/T, rs7795735; β = 0.068 SD per effect allele, SE = 0.0054, p = 1.1×10⁻³⁶). The second-strongest signal was on chromosome 5:95579013 A/AT (β = −0.050, SE = 0.0056, p = 2.2×10⁻¹⁹), followed by chromosome 17:2089848 A/G (rs2270478) (β = 0.048, SE = 0.0057, p = 5.4×10⁻¹⁷). Three loci harboured two conditionally independent signals each: the *ELN* locus (7:73318286 C/T and 7:73429482 A/T), the *HAS2* locus (8:122391384 A/G and 8:122649630 C/CT), and the *SVIL* locus (10:30076602 C/T and 10:30170487 G/T). In a sensitivity analysis with additional adjustment for SBP, DBP, and maximum and minimum aortic area (mtCOJO; Supplementary Table 4 and Supplementary Figure 2), 11 of the 17 loci retained at least one variant (the same variant before and after adjustment) at genome-wide significance. At a further three loci (loci 1, 4 and 9) genome-wide significance was reached at a different variant within 500 kb, and three loci (loci 2, 13 and 17) showed attenuation below genome-wide significance. These results support partial independence of the genetic effects on β₀ from blood pressure and aortic size.

**Figure 2.**
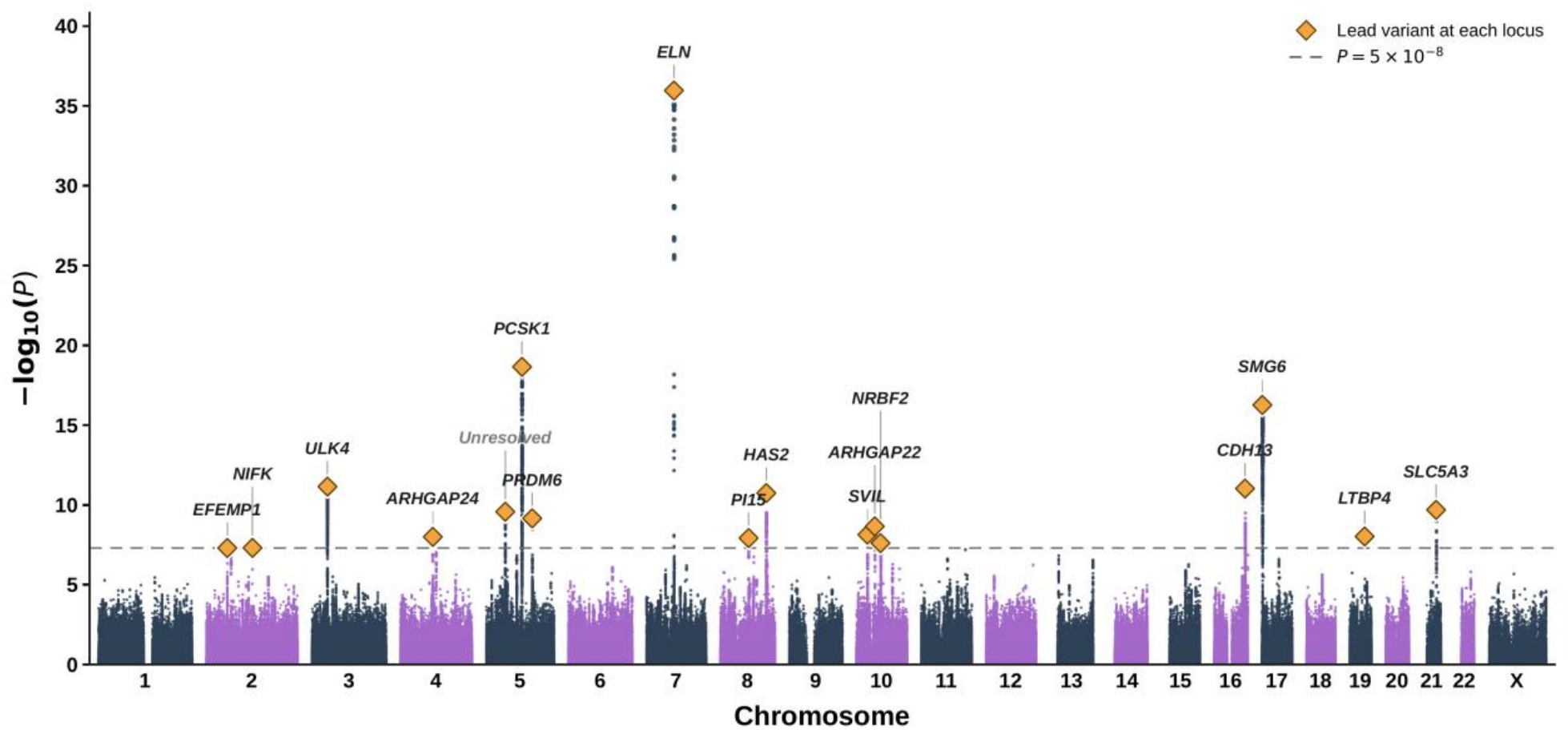
GWAS of β₀: Manhattan plot with prioritised gene annotations. Manhattan plot of −log₁₀(p-values) for all variants tested for association with β₀ (n = 45,789). The dashed horizontal line denotes the genome-wide significance threshold (p = 5×10⁻⁸). Alternating navy and purple colouring denotes alternating chromosomes. Orange diamonds mark the lead variant at each of the 17 genome-wide significant loci (Table 2), labelled with the prioritised effector gene (Supplementary Table 5); locus 5 (chromosome 5, 51.2 Mb) had no prioritised gene (“Unresolved”). GWAS, genome-wide association study.

**Table 2.**
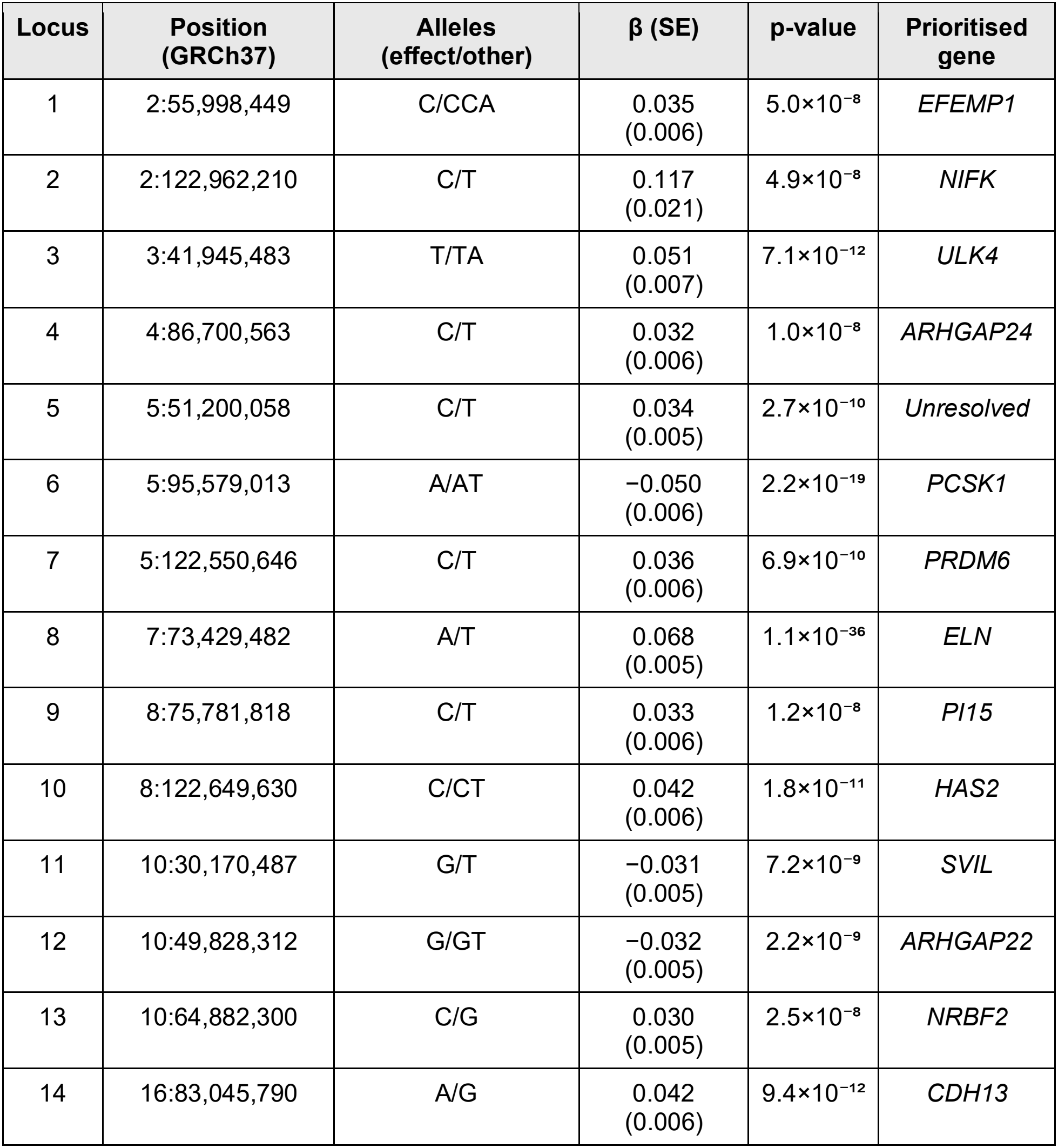
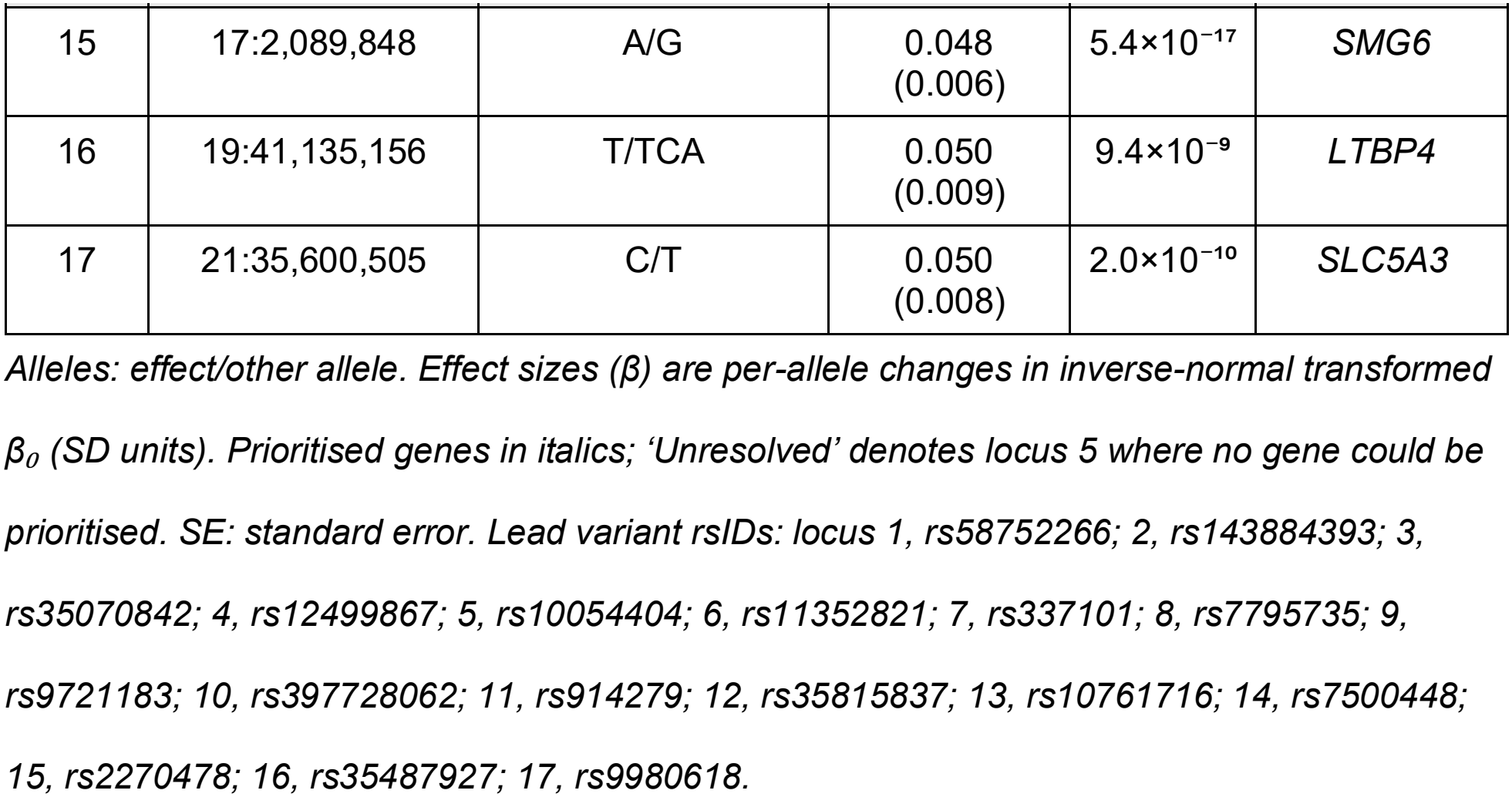
Lead variants at the 17 genome-wide significant loci from the GWAS of β₀. One variant is shown per locus (the primary signal; all 20 conditionally independent variants are listed in Supplementary Table 3). Positions are GRCh37 coordinates. rsIDs of the lead variants are given in the table footnote. Gene prioritisation scores are given in Supplementary Table 5.

### Gene prioritisation

We prioritised putative effector genes at each locus by combining four scores (PoPS, V2G, MAGMA and the distance of the gene to the lead variant), each scaled from 0 to 1, so that the total score (their mean) also ranges from 0 to 1 (see Methods). The gene with the highest total score at each locus was designated the putative effector gene, giving a prioritised gene at 16 of 17 loci (Table 2). The unresolved locus (chromosome 5:51200058) lies in a gene-sparse region in which no candidate gene had functional evidence. Total scores of the prioritised genes ranged from 0.34 (locus 2, *NIFK*) to 0.97 (locus 3, *ULK4*) and exceeded 0.73 at 11 of 16 loci (Supplementary Table 5a and Supplementary Figure 3). At five loci (2, 7, 11, 15 and 17) the prioritised gene changed when one of the four scores was omitted or its margin over the runner-up was below 0.10 (Supplementary Table 5b).

Key prioritised genes included *ELN* (7q11.23; total score = 0.878), encoding tropoelastin, the principal elastic load-bearing protein of the aortic wall; *LTBP4* (19q13.2; score = 0.920), encoding latent TGF-β binding protein 4, a regulator of elastin fibre assembly; and *HAS2* (8q24.13; score = 0.935), encoding hyaluronan synthase 2, a key ECM glycosaminoglycan biosynthesis enzyme. Additional prioritised genes included *EFEMP1* (2p16.1; score = 0.720), *NIFK* (2q14.3; score = 0.341), *ULK4* (3p22.1; score = 0.965), *ARHGAP24* (4q21.23; score = 0.937), *PCSK1* (5q15; score = 0.788), *PRDM6* (5q23.2; score = 0.670), *PI15* (8q21.13; score = 0.874), *SVIL* (10p11.23; score = 0.559), *ARHGAP22* (10q11.23; score = 0.881), *NRBF2* (10q21.3; score = 0.788), *CDH13* (16q23.3; score = 0.948), *SMG6* (17p13.3; score = 0.892), and *SLC5A3* (21q22.11; score = 0.611).

### Pathway enrichment analysis

Pathway enrichment analysis of the 16 prioritised effector genes identified 14 significantly enriched terms (g:Profiler, g:SCS-adjusted p < 0.05; Supplementary Table 6). The strongest enrichment was for the Reactome pathways molecules associated with elastic fibres (adjusted p = 1.1×10⁻³) and elastic fibre formation (adjusted p = 1.9×10⁻³), each driven by *EFEMP1*, *ELN* and *LTBP4*. Extracellular matrix assembly (GO:0085029; adjusted p = 4.1×10⁻³; *ELN*, *HAS2* and *LTBP4*), the elastic fibre cellular component (GO:0071953; adjusted p = 1.0×10⁻²; *ELN* and *LTBP4*) and the non-collagenous component of interstitial matrix (GO:0140149; adjusted p = 2.0×10⁻²; *ELN* and *LTBP4*) were also enriched. A second group of terms related to cell–matrix organisation: regulation of cellular component organisation (GO:0051128; adjusted p = 1.3×10⁻²; *ULK4*, *ARHGAP24*, *ELN*, *HAS2*, *SVIL*, *ARHGAP22*, *CDH13*, *SMG6* and *LTBP4*), focal adhesion (GO:0005925; adjusted p = 2.1×10⁻²) and cell–substrate junction (GO:0030055; adjusted p = 2.3×10⁻²), the latter two implicating *ARHGAP24*, *SVIL*, *ARHGAP22* and *CDH13*. Six Human Phenotype Ontology terms describing connective tissue phenotypes, including hernia, diverticulum and emphysema, were also enriched (adjusted p = 5.3×10⁻³ to 4.9×10⁻²), each driven by *EFEMP1*, *ELN* or *LTBP4* (with *ARHGAP24* contributing to two). The supporting annotations were a mixture of experimental and inferred (including electronic) evidence, and the focal adhesion and cell–substrate junction annotations for *SVIL*, *ARHGAP22* and *CDH13* rested on high-throughput direct assays. Full pathway results are presented in Supplementary Table 6.

### Genetic correlations of β₀ with conventional arterial stiffness and other traits

Using LDSC bivariate regression, there was a near-zero genetic correlation between β₀ and arterial stiffness measured by the UK Biobank arterial stiffness index (field 21021; n = 206,133) (r_g_ = 0.019, SE = 0.101, p = 0.85; Figure 3), suggesting that the two measures share little polygenic background. This index is a pulse waveform-based measure that, like PWV, is expected to depend on blood pressure, but it is derived from the finger pulse waveform rather than carotid–femoral transit time and has low heritability, so the estimate is imprecise (95% CI −0.18 to 0.22). Consistent with this, none of the 17 β₀ lead variants was nominally associated (p < 0.05) with the arterial stiffness index (smallest p = 0.079, at the *HAS2* locus), and none of the four genome-wide significant loci for that index lay within 500 kb of a β₀ locus (nearest 22.8 Mb; Supplementary Table 7). β₀ showed modest but significant genetic correlations with SBP (r_g_ = 0.288, SE = 0.033, p = 1.5×10⁻¹⁸), pulse pressure (r_g_ = 0.284, SE = 0.035, p = 1.2×10⁻¹⁵), and DBP (r_g_ = 0.168, SE = 0.033, p = 4.9×10⁻⁷).

**Figure 3.**
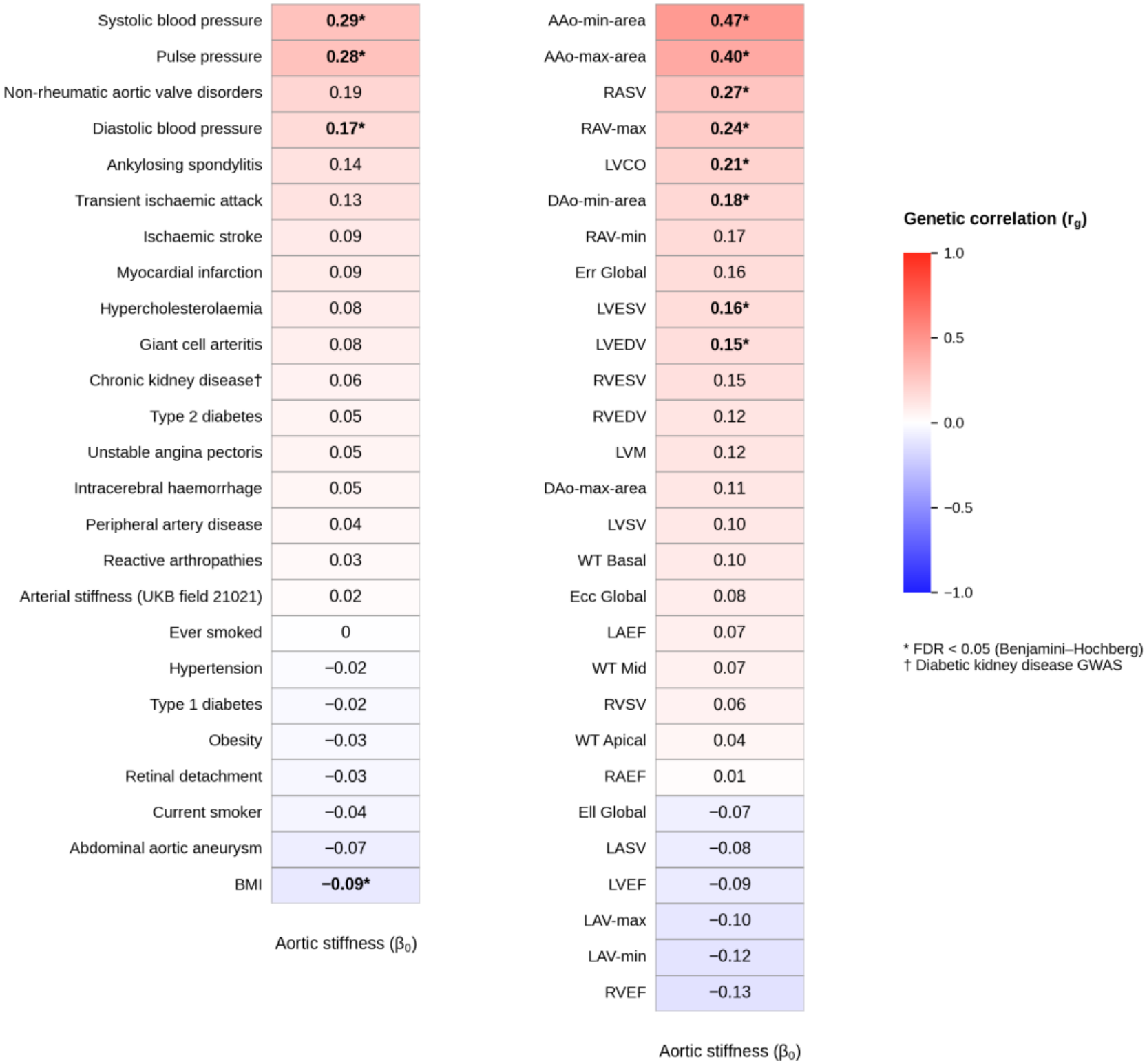
Genome-wide genetic correlations of β₀. Genetic correlations (r_g_) between β₀ and cardiovascular/cardiometabolic disease and risk-factor traits (left) and CMR-derived cardiac and aortic imaging traits (right), estimated by bivariate LDSC regression. “Arterial stiffness” denotes the UK Biobank pulse waveform-derived arterial stiffness index (field 21021). Full genetic correlation results are provided in Supplementary Table 8. Cell colour indicates the direction and magnitude of r_g_ (red, positive; blue, negative) and the value is printed in each cell. Within each panel, traits are ordered by r_g_. Asterisks mark correlations with FDR < 0.05 (Benjamini–Hochberg). † Chronic kidney disease summary statistics are from a diabetic kidney disease GWAS. Standard errors, P values and false discovery rate (Benjamini–Hochberg) q-values are given in Supplementary Table 8. Imaging trait abbreviations: AAo and DAo, ascending and descending aorta (maximum or minimum area); LA and RA, left and right atrium; LV and RV, left and right ventricle; V (max/min), volume; SV, stroke volume; EF, ejection fraction; EDV and ESV, end-diastolic and end-systolic volume; CO, cardiac output; M, mass; WT, left ventricular wall thickness (apical, mid, basal); Ecc, Err and Ell, global circumferential, radial and longitudinal strain.

A significant negative genetic correlation was observed with BMI (r_g_ = −0.094, SE = 0.027, p = 4.4×10⁻⁴), although the magnitude is small, suggesting limited overlap of polygenic signals, with greater genetic predisposition to adiposity associated with lower β₀. None of the genetic correlations with the tested CVD outcomes reached significance after correction for multiple testing (myocardial infarction r_g_ = 0.09; ischaemic stroke r_g_ = 0.09; hypertension r_g_ = −0.02; abdominal aortic aneurysm r_g_ = −0.07). The strongest genetic correlations overall were with CMR-derived ascending aortic minimum and maximum area (r_g_ = 0.47 and 0.40), consistent with β₀’s mathematical basis in aortic diameter. Modest but significant correlations were also seen with descending aortic minimum area (r_g_ = 0.18), left ventricular end-diastolic and end-systolic volume (r_g_ = 0.15 and 0.16) and cardiac output (r_g_ = 0.21), and right atrial maximum volume and stroke volume (r_g_ = 0.24 and 0.27), consistent with arterio-ventricular interaction. Correlations with cardiac ejection fraction and left ventricular wall thickness traits were, by contrast, small and inconsistent in sign (r_g_ range −0.13 to 0.10), indicating that the polygenic background of β₀ tracks aortic geometry more closely than global cardiac contractile function (Figure 3; full genetic correlation results in Supplementary Table 8).

### Mendelian randomisation

After MR-Steiger filtering to retain variants that explained more variance in the exposure than in β₀ (392, 381 and 322 SNPs for SBP, DBP and pulse pressure), genetically proxied SBP (β = 0.0099, p = 7.6×10⁻¹⁷), DBP (β = 0.0138, p = 7.9×10⁻¹³) and pulse pressure (β = 0.0103, p = 3.2×10⁻⁸) were each associated with higher β₀ (Supplementary Table 10). Without Steiger filtering, in two-sample MR analyses with β₀ as the outcome, genetically proxied SBP (β = 0.0144 per SD, 95% CI 0.0115–0.0174; IVW p = 9.64×10⁻²², 529 SNPs), DBP (β = 0.0147, 95% CI 0.0095–0.0199; IVW p = 3.43×10⁻⁸, 487 SNPs), and pulse pressure (β = 0.0227, 95% CI 0.0178–0.0276; IVW p = 1.20×10⁻¹⁹, 463 SNPs) were all strongly and positively associated with β₀, suggesting a possible causal effect of sustained haemodynamic load or BP-related remodelling processes on aortic wall material stiffness; but as blood pressure instruments may partly capture variants influencing arterial stiffness, bidirectional effects cannot be excluded. Weighted median estimates were consistent for all three traits (all p < 1×10⁻⁷) and MR-Egger intercepts provided no evidence of directional pleiotropy (p = 0.29–0.85), although instrument heterogeneity was substantial (Cochran’s Q p < 1×10⁻³⁶). Genetically proxied BMI was associated with lower β₀ (β = −0.052, 95% CI −0.087 to −0.016; IVW p = 4.2×10⁻³, 531 SNPs), consistent with the negative genetic correlation observed. The MR-Egger (β = −0.063, 95% CI −0.153 to 0.028; p = 0.18) and weighted median (β = −0.055, 95% CI −0.116 to 0.005; p = 0.074) estimates were directionally consistent but less precise and did not reach nominal significance; there was no evidence of directional pleiotropy (MR-Egger intercept p = 0.80), but there was evidence of heterogeneity (Cochran’s Q p = 2.8×10⁻⁵). As the BMI exposure GWAS included UK Biobank participants, this association should be interpreted with caution. Forest plots for blood pressure and BMI MR analyses are shown in Figure 4a and Supplementary Table 9.

**Figure 4.**
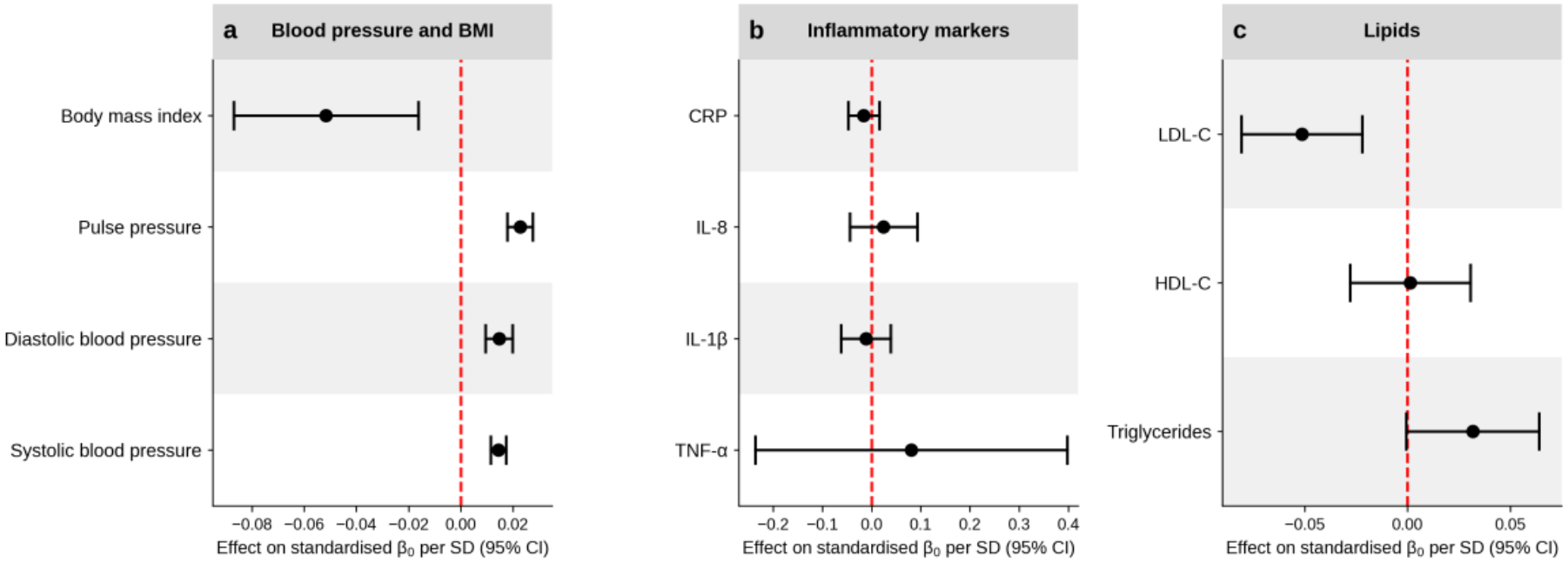
Mendelian randomisation results for causal determinants of β₀. (a) Forest plot of two-sample MR effect estimates (β per SD increase in risk factor on inverse-normal transformed β₀, 95% CI) for body mass index (BMI) and blood pressure traits (pulse pressure, diastolic blood pressure, and systolic blood pressure). (b) Forest plot for circulating inflammatory markers (CRP, IL-8, IL-1β, TNF-α); none was significantly associated with β₀. (c) Forest plot for blood lipids (LDL-C, HDL-C, triglycerides); only LDL-C showed a significant (inverse) association with β₀ (p = 5.9×10⁻⁴). All estimates shown are inverse variance weighted (IVW). Error bars show 95% confidence intervals; full results including sensitivity analyses are in Supplementary Table 9. CRP, C-reactive protein; IL-8, interleukin-8; IL-1β, interleukin-1β; TNF-α, tumour necrosis factor-α; LDL-C and HDL-C, low-density and high-density lipoprotein cholesterol; CI, confidence interval. The number of SNPs used as instruments was 463–531 for BMI and blood pressure, 3–16 for the inflammatory markers and 303–404 for the lipid traits. The Bonferroni-corrected significance threshold was P < 0.0045 (0.05/11 exposures). The BMI and blood pressure exposure GWAS include UK Biobank participants, whereas the lipid and inflammatory marker GWAS do not.

To examine directionality, we performed bidirectional MR between blood pressure traits and β₀, with MR-Steiger directionality testing (Supplementary Table 10). MR-Steiger tests supported the BP → β₀ direction for all three traits (all p < 3×10⁻⁴), and Steiger-filtered IVW estimates, retaining 392, 381 and 322 SNPs for SBP, DBP and pulse pressure respectively, remained significant (SBP β = 0.0099, p = 7.6×10⁻¹⁷; DBP β = 0.0138, p = 7.9×10⁻¹³; pulse pressure β = 0.0103, p = 3.2×10⁻⁸), although the pulse pressure estimate was attenuated by around half. In the reverse direction, using 13 β₀-associated variants as instruments, genetically proxied β₀ showed suggestive associations with SBP (IVW β = 1.44 per SD of β₀, 95% CI −0.02 to 2.90, p = 0.054; weighted median p = 9.1×10⁻⁴) and pulse pressure (IVW β = 2.31, 95% CI 0.20 to 4.41, p = 0.032; weighted median p = 4.8×10⁻³), but not DBP (IVW β = −0.87, 95% CI −2.07 to 0.34, p = 0.16). As the reverse analyses rest on only 13 instruments, they have limited power and should be interpreted cautiously. Overall, these results support an effect of blood pressure on β₀, but a bidirectional relationship, in which aortic wall stiffness also influences systolic and pulse pressure, cannot be excluded.

Among lipid traits (Figure 4c; Supplementary Table 9), genetically proxied LDL-cholesterol was associated with lower β₀ (IVW β = −0.051, 95% CI −0.081 to −0.022; p = 5.9×10⁻⁴, 303 SNPs). The weighted median (β = −0.041, p = 0.081) and MR-Egger (β = −0.041, p = 0.054) estimates were directionally consistent but did not reach nominal significance. Neither HDL-cholesterol (β = 0.001, 95% CI −0.028 to 0.031; p = 0.93) nor triglycerides (β = 0.032, 95% CI −0.001 to 0.064; p = 0.054) was significantly associated with β₀. Heterogeneity was substantial for all three lipid traits (Cochran’s Q p < 3×10⁻⁵), with no evidence of directional pleiotropy (MR-Egger intercept p > 0.4 for all). The lipid instruments were derived from a GWAS excluding UK Biobank (n = 842,635), so there was no sample overlap with the outcome. Across the 11 exposures tested, BMI, LDL-cholesterol, SBP, DBP and pulse pressure remained significant after Bonferroni correction (p < 0.0045).

Among circulating acute-phase proteins and inflammatory cytokines, MR analyses of CRP, IL-8, IL-1β, and TNF-α as exposures showed no significant associations with β₀ (all IVW p > 0.3; CRP β = −0.016, 95% CI −0.048 to 0.016, p = 0.33; IL-8 β = 0.024, 95% CI −0.044 to 0.093, p = 0.49; IL-1β β = −0.012, 95% CI −0.062 to 0.039, p = 0.66; TNF-α β = 0.081, 95% CI −0.236 to 0.398, p = 0.62; Figure 4b; Supplementary Table 9). Overall, these analyses provide no evidence that the inflammatory markers tested influence β₀, but given the small number of instruments they cannot exclude modest or even moderate effects.

## DISCUSSION

Unlike conventional measures of arterial stiffness such as PWV, which inherently conflate the intrinsic mechanical properties of the aortic wall with the haemodynamic load at the time of measurement, β₀ reflects the material stiffness of the vessel wall by standardising stiffness to a common reference pressure. The central finding of this study is that this distinction has important biological consequences: the genome-wide genetic correlation between β₀ and the UK Biobank pulse waveform-derived arterial stiffness index is close to zero (r_g_ = 0.019, p = 0.85), indicating that these two measures capture largely distinct polygenic backgrounds. Consistently, none of the loci identified for the arterial stiffness index overlapped those identified for β₀. β₀ is therefore a complementary vascular trait that plausibly gives genetic access to the structural and compositional biology of the aortic wall.

This distinction resolves a long-standing ambiguity in the arterial stiffness field. The predominant question in prior GWAS of arterial stiffness has been whether identified loci reflect true wall biology or simply captured effects acting through blood pressure. Because β₀ is standardised to a reference pressure by construction, and because it shares little polygenic background with pulse waveform-derived arterial stiffness, the 17 loci and 20 conditionally independent variants identified here can be more confidently attributed to genetic influences on the material properties of the aortic wall rather than to haemodynamic state. This is supported by the finding that 11 of 17 loci remained genome-wide significant at a variant that was significant before adjustment, and a further three at a neighbouring variant, after additional statistical adjustment for SBP, DBP, and maximum and minimum aortic area (mtCOJO), and by the biological coherence of the prioritised genes, which converge on ECM structural and remodelling pathways rather than haemodynamic regulators.

The convergence of multiple independent loci on ECM structural components is the defining biological insight of this GWAS. The *ELN* locus (7q11.23; lead variant p = 1.1×10⁻³⁶) and *LTBP4* (19q13.2) and *EFEMP1* (2p16.1; encoding fibulin-3, an elastic fibre-associated glycoprotein) together drive the enrichment of the elastic fibre cellular component (GO:0071953; adjusted p = 1.0×10⁻²) and of the Reactome pathway for elastic fibre formation (adjusted p = 1.9×10⁻³). Tropoelastin, encoded by *ELN*, is the principal load-bearing elastic polymer of the aortic wall; its polymerisation, cross-linking, and matrix assembly directly determine the wall’s stress-strain relationship and hence its stiffness at a given pressure. Pathogenic variants in *ELN* cause supravalvular aortic stenosis and Williams–Beuren syndrome, characterised by pathologically increased aortic stiffness.^12^ *LTBP4* is required for correct elastin fibre assembly and regulates *TGF-β* bioavailability; loss-of-function variants cause cutis laxa with arterial involvement.^13^ That these genes emerge as the top hits in a GWAS specifically of wall material stiffness, and not in GWAS of BP-confounded arterial stiffness, supports the biological specificity of β₀ and suggests that elastin fibre integrity is a primary genetic determinant of aortic wall mechanics in the general population.

The novel identification of *HAS2* (8q24.13; total score 0.935) suggests hyaluronan synthesis as a candidate contributor to aortic wall material properties; as this rests on a single prioritised gene, it should be regarded as hypothesis-generating. Hyaluronic acid, synthesised by *HAS2*, forms the hydrated proteoglycan scaffold of the aortic ECM, regulating the spatial organisation of collagen and elastin fibres, tissue hydration, and vascular smooth muscle cell (VSMC) phenotype. Experimental studies show that hyaluronan accumulation around VSMCs remodels the ECM and increases aortic stiffness,^14^ and hyaluronan also regulates inflammatory responses.^15^ That *HAS2* emerges in a GWAS of pressure-standardised wall stiffness, but has not been reported in GWAS of PWV, is consistent with the added value of β₀, although differences in statistical power and phenotype definition cannot be excluded. *HAS2* is also an enzyme and therefore a potentially tractable target, and whether modulating hyaluronan synthesis could alter wall stiffness independently of blood pressure may be worth further exploration.

The cytoskeletal and cell-matrix gene cluster (*ARHGAP24*, *ARHGAP22*, *SVIL*, *CDH13*, and *ULK4*) points to active VSMC mechanosensing and cytoskeletal organisation as a third tier of genetic control over aortic material properties. Rho GTPase signalling (regulated by *ARHGAP24* and *ARHGAP22*) governs VSMC contractile tone, cytoskeletal remodelling, and the balance between synthetic and contractile vascular smooth muscle cell phenotypes; supervillin (*SVIL*) modulates actomyosin tension and cell-matrix adhesion. These participate in the cellular mechanisms by which the aortic wall dynamically adjusts its compliance in response to chronic mechanical stimuli. The emergence of this cluster in a GWAS of pressure-standardised stiffness, but not in BP-confounded stiffness GWAS, also illustrates how β₀ resolves biological signals that were previously masked by BP confounding. The negative genetic correlation between β₀ and BMI, and the inverse association of genetically proxied BMI with β₀ in MR analyses, may possibly reflect adiponectin-mediated vascular remodelling, in keeping with the prioritisation of *CDH13*, which encodes T-cadherin, an adiponectin receptor; this interpretation is speculative and the mechanism requires further investigation. The inverse association with genetically proxied LDL-cholesterol was similarly unexpected, was not mirrored by HDL-cholesterol or triglycerides, and was less robust in pleiotropy-robust sensitivity analyses; it may reflect indirect or pleiotropic pathways rather than a direct effect of circulating LDL-cholesterol on wall material properties, and warrants replication.

The modest but significant genetic correlations between β₀ and blood pressure (r_g_ with SBP = 0.29, DBP = 0.17, pulse pressure = 0.28) are fully consistent with the known biology: sustained haemodynamic stress causes progressive structural remodelling of the wall (elastin fragmentation, collagen accumulation, glycosaminoglycan turnover), so genetic predisposition to higher BP would be expected to, over time, alter wall material properties. These correlations may reflect long-term biological effects of pressure on wall composition, which β₀ is designed to capture as a material property, but we cannot exclude residual confounding by blood pressure, for example through measurement error in the pressure readings used to calculate β₀, shared age-related remodelling or imperfect fit of the exponential pressure–diameter model.^16^ Consistent with this, β₀ remained correlated with blood pressure measured at imaging (r = 0.37 with SBP and 0.47 with pulse pressure; Supplementary Table 2), although this was not explained by treatment: use of blood pressure medication was not associated with β₀ after adjustment for age, sex, BMI, SBP and DBP, and the results were unchanged after excluding treated individuals. The MR analyses are consistent with this causal pathway, in which elevated BP stiffens the aortic wall, as reflected in β₀; bidirectional effects would be expected from haemodynamic considerations and cannot be excluded. Consistent with this, Steiger-filtered forward estimates remained significant, whereas reverse-direction MR provided suggestive evidence that β₀ may in turn influence systolic and pulse pressure (Supplementary Table 10), as would be expected given the contribution of aortic stiffness to pulse pressure generation. This is mechanistically distinct from the acute pressure-stiffness coupling that confounds PWV.

An alternative interpretation is that β₀ reflects a pathological, partly structural process that is complementary to the pressure-mediated component of arterial stiffening, and that may capture susceptibility to strain-mediated damage, such as elastin changes that predispose the wall to greater injury for a given change in pressure. This would be consistent with the convergence of β₀ loci on elastic fibre and extracellular matrix genes and with the modest genetic correlation with blood pressure, and it implies that individuals with a stiffer wall at a reference pressure may be more vulnerable to pressure-induced vascular damage. This interpretation is speculative and requires testing in longitudinal data.

Several limitations merit consideration. Analyses were restricted to participants of European ancestry, limiting generalisability; multi-ancestry GWAS will identify population-specific loci and improve fine-mapping resolution. Aortic diameter was derived from a single-slice CMR sequence; three-dimensional assessment of the full aortic length might provide additional biomechanical information. Blood pressure was measured at the imaging visit with the participant seated and with a peripheral (brachial) device, so it was not simultaneous with CMR acquisition, does not reflect central pressure, and does not capture long-term or continuous pressure loading; these sources of measurement error are propagated into β₀ and limit conclusions about its independence from blood pressure, and measurements in treated participants reflect pressure on treatment. We also had no independent cohort with CMR-derived β₀ in which to replicate the findings. The UK Biobank is a volunteer cohort, with known selection bias^17^ and results may not generalise to other populations, especially other ethnic groups, or those with prevalent cardiovascular disease, in whom wall material properties may be more heterogeneous. For the MR analyses, the blood pressure and BMI exposure GWAS included UK Biobank participants, introducing partial sample overlap with the outcome; instrument heterogeneity was substantial for most exposures; the cytokine analyses were limited by few instruments (3–16 variants); and the reverse-direction analyses relied on only 13 instruments. MR estimates should therefore be regarded as supportive rather than definitive. Finally, the near-zero genetic correlation was estimated against a pulse waveform-derived arterial stiffness index (UK Biobank field 21021, based on finger photoplethysmography) rather than carotid–femoral PWV; this index has low SNP heritability, making the estimate imprecise, and it was derived in the same cohort as β₀, so participants overlap (which the LDSC intercept accounts for). Genetic correlation with carotid–femoral PWV was not examined.

In conclusion, β₀ is a pressure-standardised CMR-derived imaging trait that reflects the material stiffness of the aortic wall, a vascular phenotype that conventional arterial stiffness measures cannot readily access because of their inherent blood pressure dependence. The near-zero genetic correlation with a pulse waveform-derived arterial stiffness index (r_g_ = 0.02) and the retention of 14 of 17 GWAS loci after adjustment for blood pressure and aortic size support β₀ as a complementary biological construct. A GWAS of β₀ in 45,789 individuals identified 17 independent loci, with prioritised effector genes converging on elastin fibre formation (*ELN*, *LTBP4* and *EFEMP1*) and cytoskeletal organisation, together with *HAS2* (hyaluronan synthesis), pathways and genes that are biologically coherent with wall material properties and that have not previously been highlighted by genetics of arterial stiffness. These findings define the molecular architecture of aortic wall mechanics, provide a foundation for identifying therapeutic targets that act directly on the vessel wall rather than through blood pressure, and support wider deployment of pressure-standardised vascular phenotyping in future population studies.

## METHODS

### Study population

We analysed data from the UK Biobank (UKB), a large-scale prospective cohort study enrolling approximately 500,000 community-dwelling adults aged 40–69 years at recruitment across 22 assessment centres in England, Scotland and Wales.^18^ Participants with available CMR imaging and genotype data of European ancestry were included, defined by self-reported ethnicity confirmed by principal component analysis of genetic ancestry. Participants with prior cardiovascular disease (myocardial infarction, heart failure, dilated cardiomyopathy, left ventricular systolic dysfunction, atrial fibrillation, or coronary revascularisation) at the time of imaging were excluded, leaving 45,789 individuals in the primary analytic sample (Table 1). UK Biobank received ethical approval from the National Research Ethics Service Committee North West–Haydock (11/NW/0382), and all participants provided written informed consent. Baseline characteristics were compared between males and females using two-sided Mann–Whitney U tests.

### CMR imaging and aortic diameter extraction

CMR imaging was performed at dedicated UKB imaging centres using 1.5 T Siemens Magnetom Aera scanners following a standardised acquisition protocol.^19^ Steady-state free precession cine sequences were acquired in the short-axis and long-axis planes. Ascending aortic diameter was extracted using a pre-trained convolutional neural network (CNN) trained on manually annotated CMR images and validated against expert segmentations.^20,21^ Maximum (systolic, d_s_) and minimum (diastolic, d_d_) diameters were derived from the segmented aortic cross-section from the root to the sinotubular junction. SBP and DBP were measured at the imaging visit with the participant seated, using a validated automated oscillometric device (Omron 705 IT) on the upper arm; measurements were taken at the same visit but not simultaneously with CMR acquisition.

### Pressure-standardised aortic stiffness index (β₀)

Aortic stiffness was quantified using β₀, a stiffness index standardised to a reference pressure derived from an assumed exponential pressure–diameter relationship of the arterial wall:

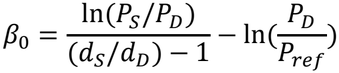

where P_s_ and P_D_ are systolic and diastolic blood pressures, P_ref_ = 100 mmHg is the standard reference pressure, and d_s_ and d_d_ are systolic and diastolic aortic diameters. This formulation accounts for the non-linear elastic behaviour of the aortic wall and is, under the assumed exponential model, independent of the pressure at which stiffness is measured.^10,11^ Although P_S_ and P_D_ appear in the equation, the first term is the conventional exponential stiffness parameter, which rises with pressure; subtracting *ln(P_D_/P_ref_)* rescales it to the common reference pressure, so that stiffness is compared across individuals at the same pressure rather than at each individual’s measured pressure.

We examined the observational association of β₀ with age, sex, BMI, SBP, DBP and pulse pressure using linear regression of z-standardised variables. Blood pressure medication at the imaging visit was defined from UK Biobank fields 6153 and 6177 (code 2, blood pressure medication). Models were fitted in all participants and in non-users, the association of medication use with β₀ was tested after adjustment for age, sex, BMI, SBP and DBP, and the incremental R² of SBP and DBP was calculated as the difference in R² between models with and without these variables (Supplementary Table 2).

### Genome-wide association study

Genotyping was performed using the UK BiLEVE Axiom Array or the UK Biobank Axiom Array, with imputation conducted against the Haplotype Reference Consortium (HRC) r1.1 panel and UK10K+1000 Genomes reference panel. We restricted analyses to variants with MAF ≥ 1% and imputation INFO ≥ 0.8. Association analysis was performed using REGENIE (v3),^22^ a whole-genome regression method specifically designed for biobank-scale studies that rigorously controls for population stratification and cryptic relatedness without requiring sample exclusion. REGENIE uses a two-step approach: in Step 1, a set of high-quality directly genotyped variants is used to fit a ridge regression model that captures polygenic background and relatedness structure across the genome; in Step 2, the leave-one-chromosome-out (LOCO) residuals from Step 1 are used to test each imputed variant for association with β₀ under an additive model. β₀ was rank-based inverse-normal transformed (mean zero, standard deviation one) before analysis, so that effect sizes are expressed in SD units of the transformed β₀. All models were adjusted for age at assessment, sex, and the first 10 genomic principal components. The genome-wide significance threshold was p < 5×10⁻⁸. Conditionally independent lead variants were identified using stepwise conditional joint analysis with GCTA-COJO^23^ (collinearity tolerance r² < 0.9). Loci were defined as 500 kb windows centred on each conditionally independent lead variant. Genomic inflation was assessed using the genomic control inflation factor (λ_GC_) and the LD score regression (LDSC) intercept. SNP-based heritability and the LDSC intercept were estimated by univariate LD score regression, using LD scores computed from the 1000 Genomes Phase 3 European reference panel (489 individuals) in 1 cM windows, with regression variants restricted to HapMap3 (1,190,321 variants genome-wide; 1,165,159 after merging with the summary statistics). The same LD scores were used as regression weights. Estimates used 200 jackknife blocks, the two-step estimator with a cutoff of 30, and the default χ² ceiling of 80.^24^ A sensitivity analysis adjusting additionally for SBP, DBP, and maximum and minimum aortic area (the inputs to the β₀ calculation) was performed using mtCOJO^25^. Summary statistics for SBP and DBP were taken from the cross-population meta-analysis of Sakaue et al. (which includes UK Biobank participants), and those for maximum and minimum aortic area from in-house GWAS in UK Biobank CMR participants; analyses were restricted to variants present in the β₀ GWAS and all covariate GWAS.^26^ A locus was considered retained if a variant within 500 kb of its lead variant that was genome-wide significant in the unadjusted GWAS remained genome-wide significant after adjustment (p < 5×10⁻⁸); loci without such a variant were further examined for any variant within 500 kb reaching adjusted p < 5×10⁻⁸ (Supplementary Table 4).

### Gene prioritisation

Putative effector genes were prioritised at each GWAS locus using a multi-evidence scoring framework combining four approaches: (1) variant-to-gene (V2G) mapping using chromatin interaction data and eQTL colocalisation with aortic tissue gene expression data (GTEx v8); (2) the Polygenic Priority Score (PoPS) integrating polygenic signal with functional annotations; ^27^ (3) gene-based association tests using MAGMA v1.10;^28^ and (4) the distance of the gene to the lead variant. Candidate genes were protein-coding genes (Ensembl release 75, GRCh37) within 500 kb of the conditionally independent lead variants at each locus. PoPS, V2G and MAGMA scores were converted to percentile ranks between 0 and 1 across all candidate genes with a score (quantile transformation), and the distance score was 1 for genes containing a lead variant and otherwise 1/(1 + d/50 kb), where d is the distance in bp from the lead variant to the nearest gene boundary. Missing scores were set to 0. The total score of each gene was the mean of the four scores and therefore lies between 0 and 1. The gene with the highest total score at each locus, among genes with at least one functional score (PoPS, V2G or MAGMA), was designated the putative effector gene, and the sensitivity of each assignment to omitting individual scores was assessed (Supplementary Table 5b).

### Pathway enrichment analysis

Pathway enrichment analysis of the prioritised effector genes was performed using gProfiler^29^ against all annotated genes as background (g:Profiler default). Gene Ontology (GO; molecular function, cellular component and biological process), KEGG, Reactome, WikiPathways, TRANSFAC, miRTarBase, Human Protein Atlas, CORUM and Human Phenotype Ontology terms were tested (accessed 1 December 2026). Significance was assessed using a hypergeometric test with multiple-testing correction using the g:Profiler g:SCS method; adjusted p < 0.05 was considered significant.

### Genetic correlations and Mendelian randomisation

Genome-wide genetic correlations between β₀ and a panel of cardiovascular and cardiometabolic traits were estimated using bivariate LDSC regression^24^ applied to publicly available and in-house GWAS summary statistics. The GWAS source for each trait is listed in Supplementary Table 8. Significant genetic correlations were declared at FDR < 0.05. To compare loci, the lead variant at each β₀ locus was looked up in the GWAS of the UK Biobank pulse waveform-derived arterial stiffness index (field 21021; Neale Lab summary statistics; nominal p < 0.05), and genome-wide significant loci for that index were checked for overlap within 500 kb of each β₀ locus (Supplementary Table 7).

Two-sample Mendelian randomisation (MR) was used to evaluate causal determinants of β₀.^30^ We tested whether genetically proxied levels of BMI,^31^ blood pressure (SBP, DBP and pulse pressure),^32^ circulating inflammatory markers (CRP, IL-8, IL-1β and TNF-α; plasma protein quantitative trait loci from the deCODE SomaScan study in Icelandic individuals)^33^ and blood lipids (LDL-C, HDL-C and triglycerides; Global Lipids Genetics Consortium release excluding UK Biobank)^34^ causally influence β₀ (exposure GWAS sources and sample sizes are given in Supplementary Table 9). Genetic instruments were selected as SNPs associated with each exposure at genome-wide significance (P < 5 × 10⁻⁸) and LD-clumped using the TwoSampleMR clump_data function against the 1000 Genomes Phase 3 European reference panel (r² < 0.001 within a 10,000 kb window), retaining the SNP with the lowest P value in each clump. Exposure and outcome datasets were harmonised using harmonise_data (action = 2), which infers the positive strand for non-palindromic SNPs and resolves palindromic SNPs by allele frequency; palindromic SNPs with intermediate allele frequencies were excluded. The BMI and blood pressure exposure GWAS included UK Biobank participants and therefore share samples with the UK Biobank-derived outcome, which can bias two-sample MR estimates towards the confounded observational association; the lipid (GLGC without-UKB release) and cytokine (deCODE, Icelandic) exposure GWAS are non-overlapping with the outcome by design. The primary MR method was inverse-variance weighted (IVW) regression; sensitivity analyses used the weighted median estimator and MR-Egger regression (the intercept testing for directional pleiotropy), and between-instrument heterogeneity was assessed using Cochran’s Q. For the bidirectional analysis, the same thresholds (P < 5 × 10⁻⁸; r² < 0.001; 10,000 kb) were applied to select β₀ instruments for the reverse direction (β₀ → blood pressure; 13 instruments), and MR-Steiger^35^ was used to test the plausibility of the assumed causal direction and, in the forward analyses, to retain only variants explaining more variance in the exposure than in the outcome (Steiger-filtered IVW). A Bonferroni-corrected threshold of P < 0.0045 (0.05/11 exposures) was used to define significance in the primary IVW analyses. Full results are provided in Supplementary Tables 9 and 10.

## Data availability statement

This research was conducted using data from the UK Biobank (Application Number 12113). The data used in this study are available to bona fide researchers upon application. Derived data generated in this study will be returned to the UK Biobank in accordance with their data sharing policy and will be made available to future approved researchers through the UK Biobank resource. Publicly available GWAS summary statistics used for the genetic correlation and Mendelian randomisation analyses are available from the respective consortia and studies cited. Summary statistics for the β₀ GWAS and for the in-house CMR trait GWAS will be deposited in the GWAS Catalog upon publication.

## Code availability

Code used for the derivation of β₀ and for the genome-wide association, genetic correlation and Mendelian randomisation analyses is provided with this submission as a Supplementary Software file and will be made publicly available in a GitHub repository upon acceptance. Analyses used publicly available software as cited in the Methods.

## Acknowledgements

This research has been conducted using the UK Biobank Resource under Application Number 12113. We thank the UK Biobank participants and the UK Biobank team for making these data available.

